# Plasma pTau217 predicts cognitive decline in de novo Parkinson’s disease

**DOI:** 10.64898/2026.12.01.26369396

**Authors:** Emadoddin Kazemi, Eleonora Fiorenzato, Angelo Antonini, Huw R. Morris

## Abstract

**Background:** Plasma phosphorylated tau 217 (pTau217) is a potential prognostic biomarker for cognitive decline in Parkinson’s disease (PD), but its relevance in early PD remains unclear.

**Objective:** To determine whether baseline plasma pTau217 predicts cognitive decline and progression in newly diagnosed, untreated PD.

**Methods:** We analyzed data from 323 participants with de novo PD enrolled in the Parkinson’s Precision Medicine Initiative. All were untreated at baseline and had baseline Montreal Cognitive Assessment (MoCA) scores ≥22. Linear mixed-effects models examined associations between baseline pTau217 and longitudinal cognition, and Cox models examined cognitive progression, defined as two consecutive available post-baseline MoCA scores ≤21.

**Results:** Baseline pTau217 was not associated with baseline MoCA score. Over a median 9-year follow-up, higher baseline pTau217 predicted faster MoCA decline (β=−0.188 points/year per standard deviation (SD) higher log10-transformed pTau217; 95% confidence interval (CI), −0.245 to −0.130; P<0.001), across multiple cognitive test outcomes. The association was stronger in amyloid-positive than amyloid-negative participants (β=−0.273 vs −0.081; interaction P=0.003) and remained significant after adjustment for amyloid status. Higher pTau217 was associated with smaller baseline hippocampal volume and remained associated with faster MoCA decline after hippocampal-volume adjustment. Higher pTau217 was associated with twice the hazard of cognitive progression (42 events; hazard ratio (HR)=2.02 per SD; 95% CI, 1.46–2.79; P<0.001). The rate of longitudinal pTau217 change did not differ significantly between progressors and non-progressors.

**Conclusions:** In de novo, untreated PD, baseline plasma pTau217 predicted cognitive decline and progression. These findings support further evaluation of pTau217 for early cognitive risk stratification in PD.

## INTRODUCTION

Cognitive decline is a major non-motor feature of Parkinson’s disease (PD) (1, 2). It can emerge early and affect several cognitive domains, but its course varies widely (1–3). Some individuals remain cognitively stable for many years, whereas others develop early cognitive impairment and progress to dementia (4). This variability highlights the need for accessible biomarkers of cognitive decline before substantial impairment develops (1, 2, 5).

The biological mechanisms underlying cognitive impairment in PD are heterogeneous (1, 6). Although α-synuclein pathology is the hallmark of PD, neuropathological studies have shown that Alzheimer’s disease (AD)-related pathology, including amyloid-β and tau deposition, is common in PD dementia and other Lewy body disorders (7, 8). This overlap suggests that AD-related co-pathology may contribute to cognitive decline in a subset of patients with PD (7, 8). In vivo assessment of AD-related pathology relies mainly on cerebrospinal fluid (CSF) biomarkers and positron emission tomography (PET), which are invasive, costly, or not widely available (9). Blood-based biomarkers therefore offer a less invasive and more scalable alternative.

Plasma phosphorylated tau at threonine 217 (pTau217) has emerged as an accurate blood-based marker of AD-related amyloid and tau pathology (10, 11). Studies in Lewy body disorders have shown that plasma pTau217 can identify AD co-pathology and is associated with cerebral amyloid burden and cognitive performance (12, 13). Recent studies have linked plasma pTau217 to neuropathologically confirmed AD co-pathology, subsequent cognitive decline, and progression to dementia in PD (14, 15). Higher pTau217 has also been associated with cognitive impairment across several domains and AD-like neurostructural changes (16, 17). However, most previous studies included PD patients across a broad range of disease and cognitive stages, providing limited evidence about its prognostic value in newly diagnosed, untreated PD. In particular, it remains unclear whether pTau217 predicts subsequent cognitive decline in PD patients in the early disease phase.

In this study, we utilized longitudinal data from the Parkinson’s Precision Medicine Initiative (PPMI) cohort study (18) to examine plasma pTau217 in a large cohort of de novo, untreated PD participants. Our primary aim was to determine whether baseline plasma pTau217 predicted subsequent decline in global cognition. Secondary aims were to examine its associations with decline in specific cognitive domains and to test whether its association with cognitive decline differed by CSF-defined amyloid status. We also examined associations with structural magnetic resonance imaging (MRI) measures and assessed whether pTau217 provided prognostic information beyond hippocampal volume. Finally, we evaluated whether baseline pTau217 predicted cognitive progression and compared longitudinal changes in plasma pTau217 between progressors and non-progressors.

## MATERIALS AND METHODS

### Study design and participants

Data were obtained from the Parkinson’s Precision Medicine Initiative (PPMI; www.ppmi-info.org), an ongoing international, multicenter, observational study designed to identify biomarkers of PD progression (18). Plasma pTau217 measurements were generated within PPMI Project 276, “Cobas Pro e801 Elecsys Phospho-Tau (217P) Immunoassay.”

The primary analytic cohort comprised participants with valid baseline plasma pTau217 measurements who had been recruited into the original PPMI de novo PD cohort. According to the PPMI protocol, eligibility for this cohort required age ≥30 years at PD diagnosis, a diagnosis of PD within two years before screening, Hoehn and Yahr stage I or II at baseline, absence of PD medication at baseline, and imaging evidence of a presynaptic dopaminergic deficit on DAT or VMAT-2 imaging (18). Participants recruited through mutation-based genetic cohorts were excluded, whereas participants recruited through the original de novo cohort who were subsequently identified as carriers of PD-associated genetic variants were retained.

For the present analysis, participants were additionally required to have a baseline Montreal Cognitive Assessment (MoCA) score ≥22, complete data on age, sex, education, APOE ε4 carrier status and disease duration, and at least one post-baseline MoCA assessment.

Among 471 participants with PD and valid baseline plasma pTau217 measurements, 344 had been recruited into the original PPMI de novo PD cohort. The remaining 127 participants, recruited outside the original de novo PD cohort, were excluded. After excluding nine participants with baseline MoCA scores <22 and 12 without a post-baseline MoCA assessment, 323 participants were included in the longitudinal analysis. No additional exclusions were required for missing covariates. Participant selection is shown in Supplementary Fig. S1.

The PPMI study was approved by the institutional review board or independent ethics committee at each participating site and all participants provided written informed consent. The present study was a secondary analysis of de-identified data obtained under the PPMI Data Use Agreement.

### Cognitive assessments

Global cognition was assessed using the MoCA, a brief cognitive screening instrument widely used in PD (19, 20). Education-adjusted scores were obtained from the curated PPMI dataset, with one point added for participants with ≤12 years of education, up to a maximum score of 30.

For the present study, we defined MoCA-based cognitive impairment as an education-adjusted MoCA score ≤21, based on a previous PPMI analysis that identified this value as the prevalence-match cutoff for impairment in two or more cognitive domains (21). All participants included in the present study had an education-adjusted MoCA score ≥22 at baseline. The cutoff was used for research stratification and should not be interpreted as establishing a clinical diagnosis of PD-MCI or PD dementia.

Cognitive test outcomes were grouped descriptively according to their predominant cognitive construct: verbal learning and memory, assessed using the Hopkins Verbal Learning Test–Revised (HVLT-R) Total Recall, Delayed Recall, Retention, and Recognition Discrimination scores; visuospatial function, assessed using the Benton Judgment of Line Orientation (JLO) test; working memory, assessed using Letter–Number Sequencing (LNS); processing speed and attention, assessed using the Symbol Digit Modalities Test (SDMT); and semantic fluency, assessed using the Semantic Fluency Test (SFT). Each test outcome was analyzed separately rather than combined into domain-level composite scores (3, 18).

### Plasma pTau217 measurement

Plasma pTau217 was measured at the Eli Lilly Clinical Diagnostics Laboratory using the automated Elecsys Phospho-Tau (217P) electrochemiluminescence immunoassay on the Roche Cobas pro e801 platform (22). The assay uses a sandwich electrochemiluminescence principle with a 60-μL plasma sample, a biotinylated pTau217-specific monoclonal antibody, and a ruthenium-labeled tau-specific monoclonal antibody. Complexes are captured by streptavidin-coated microparticles and quantified using two-point calibration and an instrument master curve generated with synthetic pTau peptide. The assay takes approximately 18 minutes.

### CSF amyloid measurement

Baseline CSF Aβ42 concentrations were obtained from the PPMI dataset, which includes valid Elecsys measurements from PPMI Projects 125 and 159. Amyloid positivity was defined as a CSF Aβ42 concentration of 683 pg/mL or lower, using a previously established PPMI-specific threshold that accounts for preanalytical differences between PPMI and AD reference cohorts (23, 24). Participants with CSF Aβ42 concentrations above 683 pg/mL were classified as amyloid-negative. CSF Aβ42 was also analyzed as a continuous variable to assess whether the findings depended on the choice of the cutoff.

### Structural MRI measures

Baseline T1-weighted structural MRI measures were obtained from the PPMI analysis-ready imaging release and matched to each participant’s baseline plasma sample using participant identifiers and visit codes. Images were processed as part of the PPMI analysis-ready imaging pipeline using FreeSurfer version 7.3.2 within the anatomical workflow of fMRIPrep version 23.1.3, with image-quality metrics generated using MRIQC version 23.1.0. No raw MRI processing was performed as part of the present study.

Total hippocampal volume was calculated as the sum of the left and right hippocampal volumes. These analyses included participants with nonmissing, finite, and positive values for left and right hippocampal volumes and estimated total intracranial volume (eTIV).

For exploratory analyses, we selected the entorhinal, inferior temporal, middle temporal, and fusiform regions in each hemisphere based on previously described AD-signature temporal regions of interest (25). The AD cortical-thickness composite was calculated as the unweighted mean of the eight regional thickness values obtained from the FreeSurfer Desikan–Killiany parcellation.

All eight regional measurements were required to be available and within the prespecified range of 0.5–5.0 mm. MRI measures were standardized within the MRI analytic sample, while pTau217 retained its standardization from the full study cohort.

### Statistical analysis

Continuous variables were summarized as mean ± standard deviation or median [interquartile range], as appropriate, and categorical variables as number and percentage. Baseline characteristics were summarized for the overall cohort. Plasma pTau217 was log10-transformed and standardized, with effect estimates reported per 1-SD higher log10-transformed pTau217. Its association with baseline MoCA score was examined using linear regression adjusted for age, sex, education, APOE ε4 carrier status, and disease duration.

Associations between baseline pTau217 and MoCA scores over time were examined using linear mixed-effects models including time, pTau217, and their interaction, adjusted for the same covariates, with participant-specific random intercepts and slopes. The time × pTau217 coefficient represented the difference in annual MoCA score change (points/year) per 1-SD higher baseline pTau217. The same mixed-effects framework was applied to eight standardized cognitive test outcomes, with coefficients expressed as differences in annual change in standard-deviation units. Benjamini–Hochberg false-discovery-rate (FDR) correction was applied to the P values for the time × pTau217 interactions across the eight cognitive test outcomes.

Among participants with available CSF Aβ42 measurements, baseline log10-transformed pTau217 was compared between amyloid-positive and amyloid-negative participants using linear regression adjusted for age, sex, and APOE ε4 carrier status. Estimates were back-transformed and reported as geometric-mean ratios and percentage differences. Effect modification by amyloid status was examined using a time × pTau217 × amyloid-status interaction within the longitudinal mixed-effects model. Complementary analyses replaced categorical amyloid status with continuous standardized CSF Aβ42 and additionally adjusted the primary longitudinal model for amyloid status.

Associations between baseline pTau217 and structural MRI measures were examined using linear regression adjusted for age, sex, education, APOE ε4 carrier status, and disease duration. The hippocampal-volume model additionally included estimated total intracranial volume (eTIV), and robust standard errors (HC3) were used for inference. Associations with subsequent MoCA change were examined within the MRI subset using the same mixed-effects framework, additionally adjusted for eTIV. Each single-marker model included one marker (pTau217 or hippocampal volume) and its interaction with time, whereas the combined model included both markers and their respective interactions with time. For consistency of interpretation across markers, longitudinal MRI estimates were expressed per 1-SD lower volume or thickness, such that negative interaction coefficients indicated faster cognitive decline.

The combined model was compared with each single-marker model using likelihood-ratio tests to assess the joint contribution of the additional marker and its interaction with time. Changes in Akaike information criterion, Bayesian information criterion, and marginal R² were also examined.

Exploratory analyses evaluated the AD cortical-thickness composite using the corresponding regression and mixed-effects models, with eTIV omitted from the cross-sectional cortical-thickness model. Sensitivity analyses repeated the hippocampal-volume models after excluding one participant with both an extreme hippocampal-volume value and extreme image-quality metrics, while retaining the original standardization parameters.

Progression to cognitive impairment was defined as two consecutive available post-baseline MoCA scores ≤21. Event time was assigned to the first assessment in the qualifying pair. Participants without an event were censored at their last available MoCA assessment.

Baseline pTau217 concentrations were compared between progressors and non-progressors using linear regression adjusted for age, sex, education, APOE ε4 carrier status, disease duration, and baseline MoCA. Estimates were back-transformed and reported as geometric-mean ratios and percentage differences. Cox proportional-hazards models, with Efron handling of ties, examined associations between baseline pTau217 and progression and were adjusted for the same covariates. Proportional-hazards assumptions were assessed using Schoenfeld residuals. For the MoCA-defined progression outcome, model-standardized cumulative risks at 5 and 10 years were estimated at baseline pTau217 levels corresponding to 1 SD below the mean, the mean, and 1 SD above the mean.

Among participants with at least two valid pTau217 measurements, longitudinal biomarker change was examined using mixed-effects models with participant-specific random intercepts and slopes. Models evaluated overall annual change. Differences in annual change between progressors and non-progressors were assessed using a time × progression-status interaction, adjusted for age, sex, APOE ε4 carrier status, and disease duration. Log10-scale estimates were back-transformed to annual percentage changes; comparisons according to subsequent progression status were considered descriptive.

Additional sensitivity analyses restricted MoCA follow-up to the first 5 and 10 years, included interactions between time and all baseline covariates, additionally adjusted for estimated glomerular filtration rate, excluded participants with an absolute standardized log10-pTau217 value >3, and restricted the analysis to participants with sporadic PD. Estimated glomerular filtration rate was calculated from the screening or baseline creatinine measurement using the 2021 CKD-EPI creatinine equation. The primary analysis retained all participants with valid baseline pTau217 measurements.

Mixed-effects models were fitted using maximum likelihood. Analyses used all available observations without imputation. Tests were two-sided, with P<0.05 considered statistically significant unless correction for multiple testing was applied. Analyses were performed using R version 4.4.1.

Use of artificial intelligence-assisted tools: During manuscript preparation, the corresponding author used ChatGPT (OpenAI) to assist with language editing, readability, and the development and debugging of R code used for statistical analyses and figure generation. All analytical decisions, code, statistical outputs, figures, and AI-assisted text were reviewed and finalized by the corresponding author. The corresponding author takes full responsibility for the accuracy, interpretation, and integrity of the work.

## RESULTS

### Participant characteristics

The final cohort comprised 323 participants with de novo PD who were untreated at baseline. Participants contributed 2,971 MoCA assessments, with a median of 9 assessments per participant (interquartile range [IQR], 6–12) over a median follow-up of 9 years (IQR, 6–13; range, 1–15 years).

Baseline characteristics and follow-up data for the overall cohort are presented in Table 1. The mean age was 61.53 years, 212 participants (65.6%) were male, and the median disease duration was 0.36 years. The median baseline MoCA score was 28 (IQR, 26–29). The median baseline plasma pTau217 concentration was 0.151 pg/mL (IQR, 0.122–0.196).

**Table 1.** Baseline characteristics and follow-up of the overall analytic cohort (N=323)

| **Characteristic** | **Overall PD cohort** |
|---|---|
| **Age, years** | 61.53 ± 9.60 |
| **Male, n (%)** | 212 (65.6) |
| **Education, years** | 15.60 ± 2.75 |
| **PD duration, years** | 0.36 [0.21–0.69] |
| **Baseline MoCA score** | 28 [26–29] |
| **APOE ε4 carriers, n (%)** | 83 (25.7) |
| **Plasma pTau217, pg/mL** | 0.151 [0.122–0.196] |
| **CSF Aβ42, pg/mL\*** | 803.80 [589.70–1014.75] |
| **Amyloid-positive, n (%)\*** | 105 (35.8) |
| **Total hippocampal volume, mm<sup>3</sup>\*** | 8339.30 [7694.97–8984.02] |
| **AD cortical-thickness composite, mm\*** | 2.92 [2.81–3.01] |
| **eGFR, mL/min/1.73 m<sup>2</sup>\*** | 82.43 ± 14.86 |
| **Follow-up, years** | 9 [6–13] |
| **MoCA assessments per participant** | 9 [6–12] |
| **Total MoCA assessments, n** | 2,971 |

Data are presented as mean ± standard deviation, median [interquartile range], or n (%), as appropriate. Percentages and summary statistics are based on available data. \*CSF Aβ42 and amyloid status were available for 293 participants, structural MRI measures for 278, and eGFR for 320. Amyloid positivity was defined as CSF Aβ42 ≤683 pg/mL. All participants were untreated at baseline. Aβ42, amyloid-β 1–42; AD, Alzheimer’s disease; APOE, apolipoprotein E; CSF, cerebrospinal fluid; eGFR, estimated glomerular filtration rate; MoCA, Montreal Cognitive Assessment; PD, Parkinson’s disease; pTau217, phosphorylated tau at threonine 217.

### Baseline plasma pTau217 predicts longitudinal cognitive decline

Baseline plasma pTau217 was not associated with baseline MoCA score after adjustment for age, sex, education, APOE ε4 carrier status, and disease duration (β=0.113 points per 1-SD higher log10-transformed pTau217; 95% CI, −0.125 to 0.351; P=0.350). In contrast, higher baseline pTau217 was associated with faster subsequent MoCA decline (β=−0.188 points/year per SD; 95% CI, −0.245 to −0.130; P<0.001; Fig. 1).

**Fig. 1.**
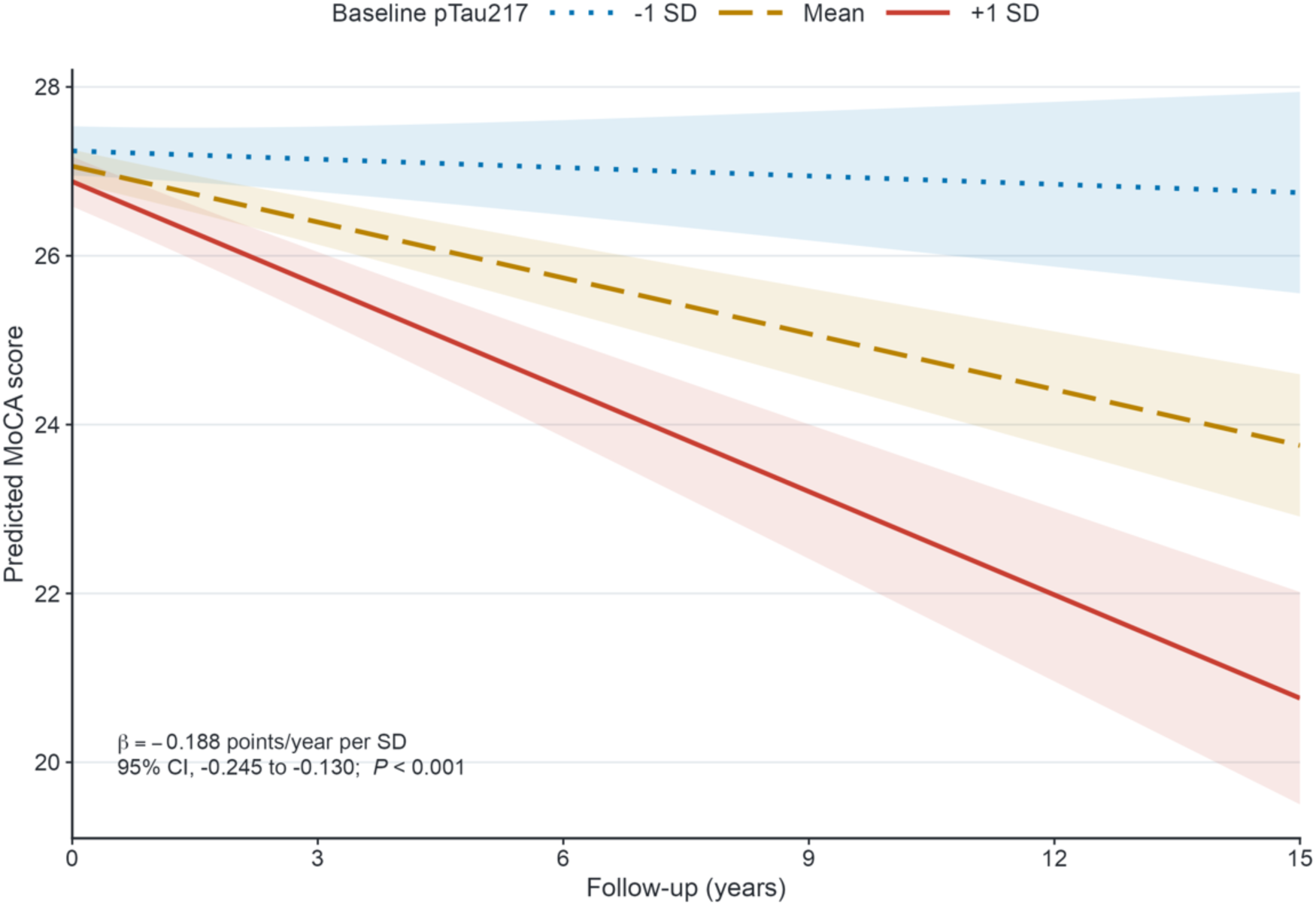
Adjusted MoCA trajectories according to baseline plasma pTau217. Lines show predicted MoCA scores at baseline pTau217 levels of −1 SD, the mean, and +1 SD; shaded areas represent 95% confidence intervals. The model was adjusted for age, sex, education, APOE ε4 carrier status, and disease duration. pTau217 was log10-transformed and standardized

The association remained evident across sensitivity analyses incorporating covariate × time interactions, restricting follow-up to 5 or 10 years, additionally adjusting for eGFR, excluding extreme pTau217 values, and restricting the sample to sporadic PD (Supplementary Table S1).

Higher baseline pTau217 was associated with faster decline in seven of the eight cognitive test outcomes after false-discovery-rate correction, spanning verbal learning and memory (HVLT-R Total Recall, Delayed Recall, and Retention), visuospatial function (JLO), processing speed and attention (SDMT), working memory (LNS), and semantic fluency (SFT). No significant association was observed for HVLT-R Recognition Discrimination (β=−0.006 SD/year; *P*_FDR_=0.376). Effect estimates and 95% confidence intervals are presented in Fig. 2, with full results provided in Supplementary Table S2.

**Fig. 2.**
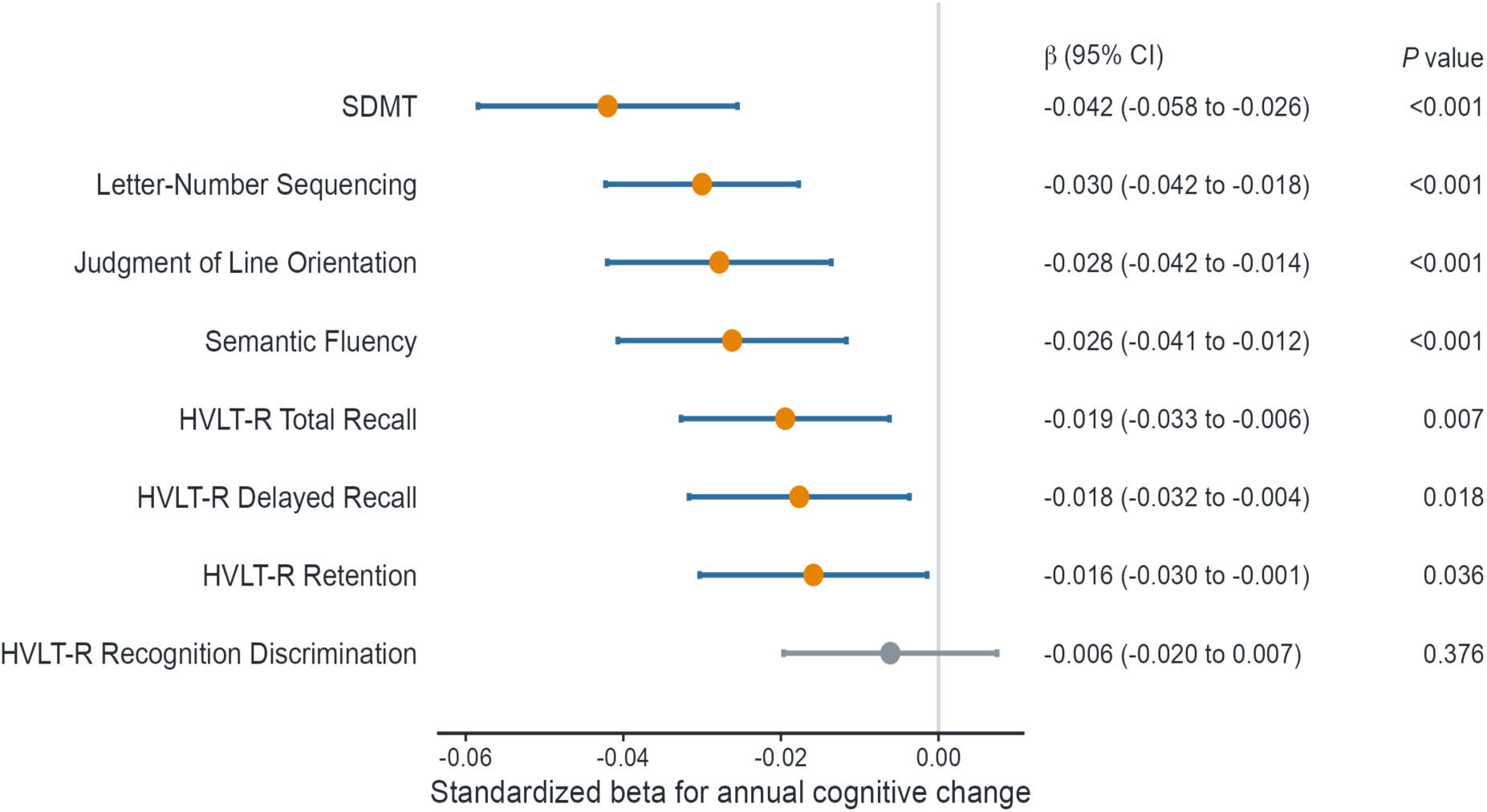
Baseline plasma pTau217 and annual change in cognitive test performance. Points and horizontal lines represent adjusted standardized β estimates and 95% confidence intervals. Displayed P values are FDR-adjusted (P_FDR_); orange points denote P_FDR_<0.05. Models were adjusted for age, sex, education, APOE ε4 carrier status, and disease duration. HVLT-R, Hopkins Verbal Learning Test–Revised; JLO, Judgment of Line Orientation; LNS, Letter–Number Sequencing; SFT, Semantic Fluency Test; SDMT, Symbol Digit Modalities Test

### Plasma pTau217 and cognitive decline according to amyloid status

Among 293 participants with available CSF Aβ42 measurements, 105 (35.8%) were amyloid-positive (CSF Aβ42 ≤683 pg/mL) at baseline. Baseline plasma pTau217 was higher in amyloid-positive participants (median [IQR], 0.174 [0.135–0.242] pg/mL) than in amyloid-negative participants (0.144 [0.120–0.177] pg/mL). After covariate adjustment, pTau217 was 25.1% higher in the amyloid-positive group (geometric-mean ratio, 1.25; 95% CI, 1.14–1.37; P<0.001; Fig. 3a).

**Fig. 3.**
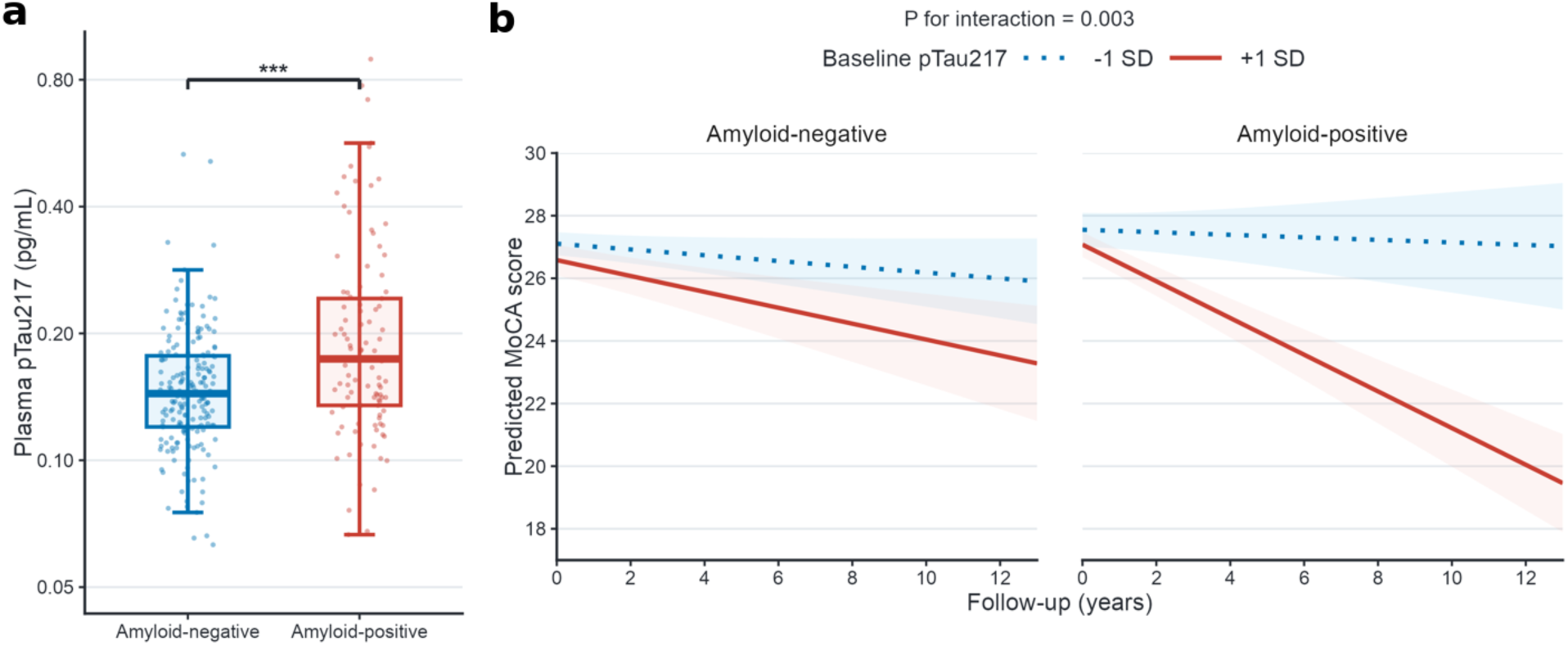
Plasma pTau217 and cognitive decline according to CSF-defined amyloid status. (a) Baseline pTau217 distributions by amyloid status. Boxes show medians and interquartile ranges, whiskers extend to 1.5 times the interquartile range, and points represent participants. ***P<0.001 for the adjusted comparison. (b) Adjusted MoCA trajectories at −1 SD and +1 SD baseline pTau217. Shaded areas represent 95% confidence intervals. The between-group comparison in panel a was adjusted for age, sex, and APOE ε4 carrier status. The longitudinal model in panel b was additionally adjusted for education and disease duration.

Higher pTau217 was strongly associated with faster decline in amyloid-positive participants (β=−0.273 points/year per SD; 95% CI, −0.359 to −0.186; P<0.001), whereas the association was weaker and did not reach statistical significance in amyloid-negative participants (β=−0.081; 95% CI, −0.172 to 0.010; P=0.082). The time × pTau217 × amyloid status interaction was significant (β=−0.192; 95% CI, −0.318 to −0.066; P=0.003; Fig. 3b).

A consistent interaction was observed when CSF Aβ42 was examined continuously (P<0.001). Higher baseline pTau217 remained associated with faster MoCA decline after additional adjustment for amyloid status (β=−0.183; 95% CI, −0.246 to −0.119; P<0.001; Supplementary Table S3).

### Secondary analyses: structural MRI and cognitive progression

#### Structural MRI

Baseline structural MRI data were available for 278 participants, contributing 2,582 MoCA observations. Higher baseline plasma pTau217 was associated with lower total hippocampal volume (standardized β=−0.221; 95% CI, −0.348 to −0.093; P<0.001; Fig. 4a).

**Fig. 4.**
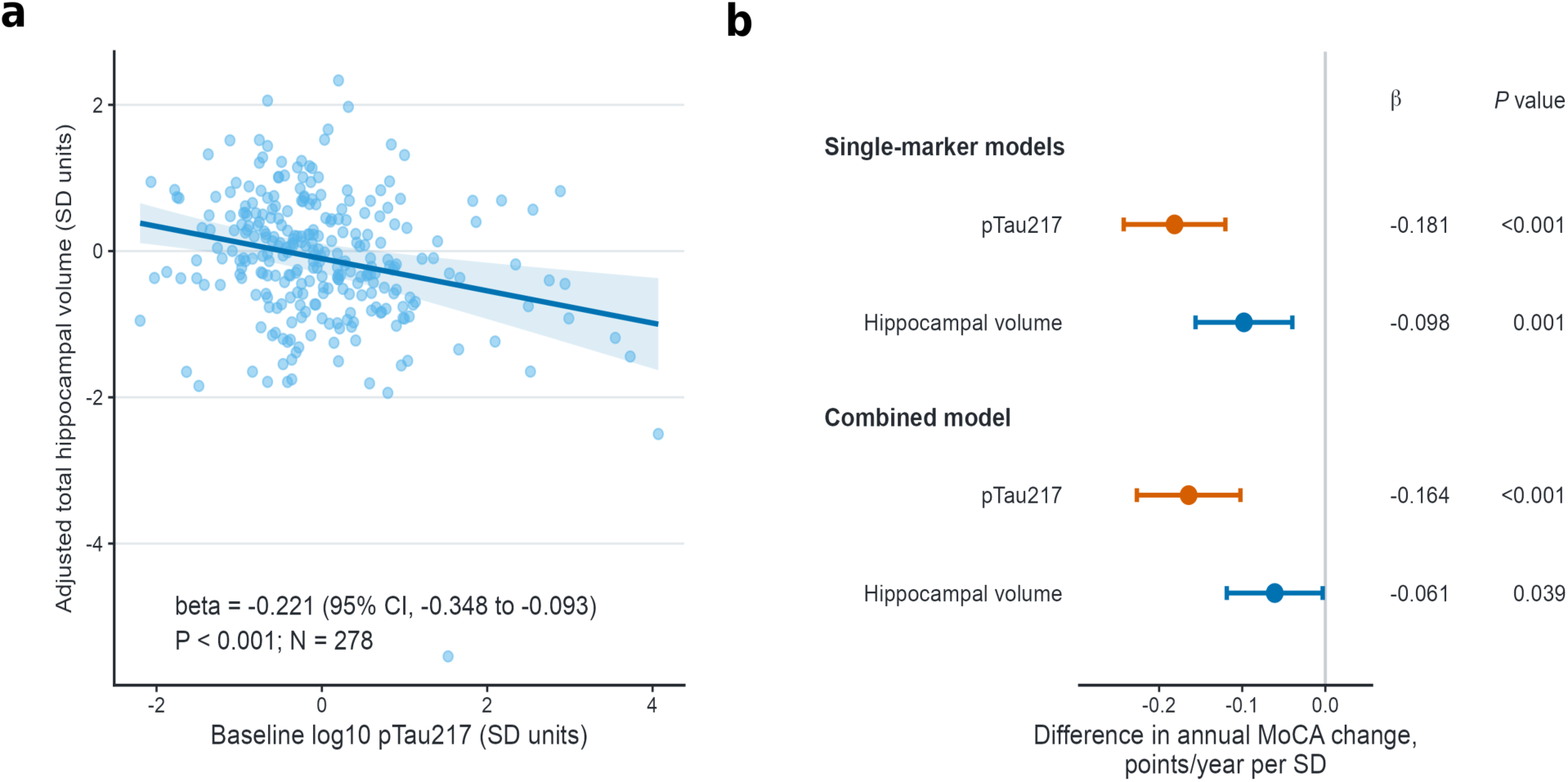
Baseline plasma pTau217, hippocampal volume, and subsequent cognitive decline. (a) Adjusted association between standardized baseline pTau217 and total hippocampal volume; shading represents the HC3 robust 95% confidence interval. (b) Associations of pTau217 and hippocampal volume with annual MoCA change in single-marker and combined models. Hippocampal-volume effects are expressed per 1-SD lower volume. Models included age, sex, education, APOE ε4 carrier status, disease duration, and intracranial volume.

In the combined longitudinal model including both markers and their interactions with time, pTau217 remained associated with faster MoCA decline after adjustment for hippocampal volume (β=−0.164; 95% CI, −0.227 to −0.102; P<0.001). Smaller hippocampal volume also remained associated with faster decline after adjustment for pTau217 (β=−0.061 points/year per 1-SD lower volume; 95% CI, −0.119 to −0.003; P=0.039; Fig. 4b).

Adding the pTau217 main effect and its interaction with time to the hippocampal-volume model improved model fit (likelihood-ratio χ²[2]=28.06; P<0.001). Single-marker estimates and detailed model comparisons are reported in Supplementary Table S4.

After excluding one participant with an extreme hippocampal-volume value and extreme image-quality metrics, the pTau217 estimate remained essentially unchanged (β=−0.162; P<0.001), whereas the hippocampal-volume estimate decreased modestly in magnitude and no longer reached statistical significance (β=−0.052; P=0.091). Exploratory analyses showed no significant association of the AD cortical thickness composite with baseline pTau217 or subsequent MoCA decline; these analyses are reported in Supplementary Table S4.

### MoCA-defined cognitive progression

During follow-up, 42 of 323 participants (13.0%) met the criterion for progression to MoCA-defined cognitive impairment (two consecutive available post-baseline MoCA scores ≤21).

Baseline plasma pTau217 was higher in progressors than in non-progressors (median [IQR], 0.1990 [0.1403–0.2428] vs 0.1470 [0.1210–0.1840] pg/mL). After covariate adjustment, pTau217 was 31.0% higher in progressors (geometric-mean ratio, 1.31; 95% CI, 1.15–1.49; P<0.001; Fig. 5a).

**Fig. 5.**
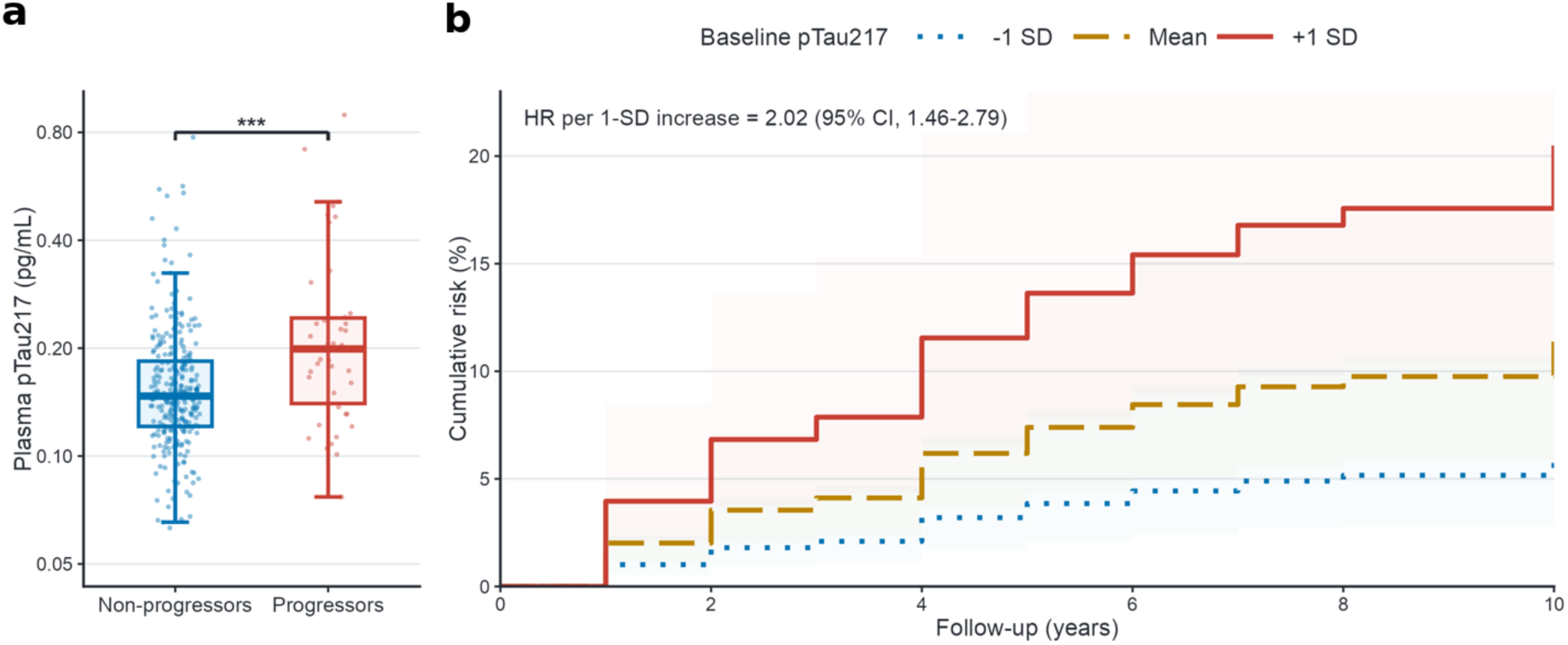
Baseline plasma pTau217 and MoCA-defined cognitive progression. (a) Baseline pTau217 distributions in progressors and non-progressors. Boxes show medians and interquartile ranges, whiskers extend to 1.5 times the interquartile range, and points represent participants. ***P<0.001 for the adjusted comparison. (b) Model-estimated cumulative risk at −1 SD, the mean, and +1 SD baseline pTau217; shaded areas represent 95% confidence intervals. Progression was defined as two consecutive available post-baseline MoCA scores ≤21. Models were adjusted for age, sex, education, APOE ε4 carrier status, disease duration, and baseline MoCA

Each 1-SD increase in log₁₀-transformed baseline pTau217 was associated with approximately twice the hazard of MoCA-defined cognitive progression (HR=2.02; 95% CI, 1.46–2.79; P<0.001; Fig. 5b). There was no evidence of violation of the proportional-hazards assumption for pTau217 or the overall model. The fully adjusted model had an apparent C-index of 0.830. Baseline pTau217 levels corresponding to 1 SD below the mean, the mean, and 1 SD above the mean on the log₁₀ scale were 0.105, 0.160, and 0.244 pg/mL, respectively. Model-standardized cumulative risks at 5 and 10 years were 3.9% and 6.2%, respectively, at the lower pTau217 level (0.105 pg/mL), compared with 13.6% and 20.5% at the higher level (0.244 pg/mL; Supplementary Table S5).

Exploratory analyses included 801 serial pTau217 measurements from 295 participants. Plasma pTau217 increased by an estimated 3.3% per year (95% CI, 2.8–3.8%), with no significant difference in the annual rate of change between progressors and non-progressors (time × progression-status interaction, P=0.373; Supplementary Table S6).

## DISCUSSION

In this longitudinal study of 323 participants with de novo PD who were untreated at baseline, plasma pTau217 was not associated with baseline MoCA scores. In contrast, higher baseline pTau217 predicted faster decline in both MoCA scores and test performance across multiple cognitive test outcomes and was associated with a greater hazard of MoCA-defined cognitive progression. The association between pTau217 and MoCA decline was substantially stronger in amyloid-positive participants. Higher pTau217 was also associated with smaller hippocampal volume, and its association with subsequent MoCA decline persisted after adjustment for this MRI measure.

Previous studies have linked higher plasma pTau217 to both lower baseline cognitive performance (15, 16) and subsequent cognitive decline and progression (14, 15). However, these cohorts spanned broader cognitive stages and longer disease durations (14–16). In our de novo, untreated cohort with baseline MoCA score ≥22, pTau217 was not associated with baseline MoCA scores. This null cross-sectional finding is consistent with Kouchache et al., who likewise found no clear association between pTau217 and cognitive impairment in PD without dementia (26). The restricted baseline cognitive range and potential ceiling effects of the MoCA may have contributed to this finding. Nevertheless, pTau217 may inform subsequent cognitive trajectories in early PD even when an association with concurrent global cognition is not evident.

The association was not limited to global cognition. Higher baseline pTau217 was associated with decline across several cognitive functions, consistent with previous findings in PD (16) with the largest standardized effect estimates observed for processing speed and attention (SDMT) and working memory (LNS). AD-related co-pathology, together with α-synuclein pathology and cholinergic dysfunction, may contribute to dysfunction across distributed frontostriatal and attentional-executive networks (27), potentially contributing to the associations observed even in newly diagnosed patients. However, these mechanisms were not directly assessed, and the analyses concerned individual test outcomes rather than domain-level composite scores, with several memory outcomes derived from the same test.

Plasma pTau217 was higher in amyloid-positive participants, and its association with MoCA decline was substantially stronger in this group. A similar pattern was observed when CSF Aβ42 was analyzed continuously. Together, these findings suggest that AD co-pathology may contribute to the association between pTau217 and cognitive decline in PD. This interpretation is consistent with neuropathological and biomarker studies in Lewy body disorders (7, 8) and with plasma biomarker studies showing that pTau217 identifies AD-related co-pathology in these disorders (12–14). The association remained significant after adjustment for amyloid status, but this does not demonstrate an effect independent of amyloid pathology. CSF Aβ42 primarily reflects amyloid pathology (28), whereas plasma pTau217 is associated with both amyloid- and tau-related processes (10, 11). In addition, adjustment for binary amyloid status may incompletely account for variation in amyloid burden. Thus, pTau217 may retain prognostic information related to AD co-pathology that is not fully captured by CSF-defined amyloid status.

In our exploratory analyses, the association between pTau217 and MoCA decline persisted after adjustment for hippocampal volume or the AD cortical-thickness composite. Adding pTau217 to the hippocampal-volume model also improved model fit. These findings suggest that baseline MRI markers of neurodegeneration did not fully account for the association between pTau217 and cognitive decline.

The associations of baseline pTau217 with subsequent cognitive decline and progression support its potential as an early prognostic marker in PD. Importantly, this prognostic value was observed in de novo, untreated participants without baseline MoCA-defined cognitive impairment, suggesting that increased risk may be identified before sustained low MoCA performance emerges. These findings support further evaluation of baseline pTau217 for cognitive risk stratification and clinical-trial enrichment (29). However, independent validation and assessment of its predictive value beyond clinical factors are needed before pTau217 can be used for individual risk prediction.

Previous work found that plasma pTau217 increased more rapidly in participants with PD who subsequently developed cognitive impairment (14). In our de novo, untreated cohort, plasma pTau217 increased at an average rate of 3.3% per year, but its rate of change did not differ significantly between progressors and non-progressors. In early PD, individuals harboring AD co-pathology may already exhibit elevated baseline pTau217 levels reflecting amyloid-driven tau phosphorylation. Baseline pTau217 may therefore capture pathological processes relevant to subsequent cognitive progression, even when differences in longitudinal biomarker change are not evident. Differences in disease stage, cognitive composition, sampling schedules, and progression definitions may explain the contrasting findings across studies.

This study has several strengths. It focused on well-characterized, de novo, untreated PD participants without baseline MoCA-defined cognitive impairment. The study included repeated cognitive assessments over a median of 9 years and analyses of global cognition, individual cognitive test outcomes, amyloid status, and MoCA-defined cognitive progression. The main association remained significant when analyses were restricted to the first 5 and 10 years of follow-up and after adjustment for renal function.

Several limitations warrant consideration. The observational design precludes causal inference, and the selected PPMI population may limit generalizability. MoCA thresholds do not establish clinical diagnoses or functional impairment. Participants may have had PD-MCI at baseline, and the progression criterion could not distinguish PD-MCI from dementia. Only 42 progression events occurred, limiting precision. Amyloid status was unavailable for some participants and relied on CSF Aβ42 rather than amyloid PET or the Aβ42/Aβ40 ratio, allowing potential misclassification. Limited serial pTau217 measurements constrained characterization of biomarker trajectories. Repeated MoCA administration may introduce practice effects, particularly early in follow-up. Changes in dopaminergic treatment were not modeled and may have influenced cognitive performance. Requiring two consecutive low MoCA scores was intended to reduce sensitivity to transient fluctuations but may have limited event ascertainment among participants who died or discontinued follow-up after a single low score. Such participants were censored at their last available assessment, and potentially informative attrition may have biased progression estimates. Finally, the findings have not been validated in an independent cohort, and the predictive performance of pTau217 for individual patients remains to be established.

In conclusion, higher baseline plasma pTau217 predicted subsequent cognitive decline and progression to MoCA-defined cognitive impairment in participants with de novo PD who were untreated at baseline. Plasma pTau217 may therefore support early cognitive risk stratification and clinical-trial enrichment. Independent validation and formal evaluation of predictive performance will be needed before it can be applied to individual risk prediction.

## Data Availability

All data produced in the present study are available upon reasonable request to the authors

## Acknowledgements

Data used in the preparation of this article were obtained in May 2026 from the Parkinson’s Precision Medicine Initiative (PPMI) database (www.ppmi-info.org/access-data-specimens/download-data), RRID: SCR_006431. For up-to-date information on the study, visit www.ppmi-info.org.

PPMI, a public-private partnership, is funded by the Michael J. Fox Foundation for Parkinson’s Research and funding partners, including AbbVie, Alamar Biosciences, Aligning Science Across Parkinson’s, Arrowhead Pharma, AskBio, BIAL, BioArctic, Biohaven, BlueRock Therapeutics, Bristol-Myers Squibb, Calico Labs, Capsida Biotherapeutics, Critical Path Institute, DaCapo Brainscience, Denali, Edmond J. Safra Foundation, Eli Lilly, Gain Therapeutics, GE HealthCare, Genentech, GSK, Insitro, Johnson & Johnson Innovative Medicine, Lundbeck, Merck, Neumora, Neuron23, Novartis, Regeneron, Roche, Sanofi, Tenvie, UCB, VanquaBio, Voyager Therapeutics, and the Weston Family Foundation.

## Statements and Declarations

Ethics approval and consent to participate: The PPMI study was approved by the institutional review boards or independent ethics committees at participating sites, and all participants provided written informed consent before enrollment. The present study was a secondary analysis of de-identified data obtained from the PPMI database under the PPMI Data Use Agreement.

## Consent for publication

Not applicable

## Author contributions

E.K. conceived and organized the study, conducted the research, designed and performed the statistical analyses, and drafted the manuscript.

E.F. contributed to study conception and statistical analysis design, reviewed and critiqued the analyses, and critically revised the manuscript.

H.R.M. and A.A. contributed to study conception, reviewed and critiqued the analyses, and critically reviewed the manuscript. All authors reviewed the manuscript.

## Availability of data and materials

The de-identified PPMI data analyzed in this study are available to qualified researchers through the PPMI data portal (www.ppmi-info.org/access-data-specimens/download-data) following registration and agreement to the PPMI Data Use Agreement. Participant-level PPMI data cannot be redistributed by the authors.

## Supplementary Information

Supplementary Fig. S1 and Tables S1–S6 report participant selection, sensitivity analyses, cognitive test outcomes, amyloid analyses, MRI models, cognitive progression, and serial pTau217 analyses.

