## Supplementary Information for "Plasma pTau217 predicts cognitive decline in de novo Parkinson’s disease"

Corresponding author: Emadoddin Kazemi; email: emadkazemi99@gmail.com


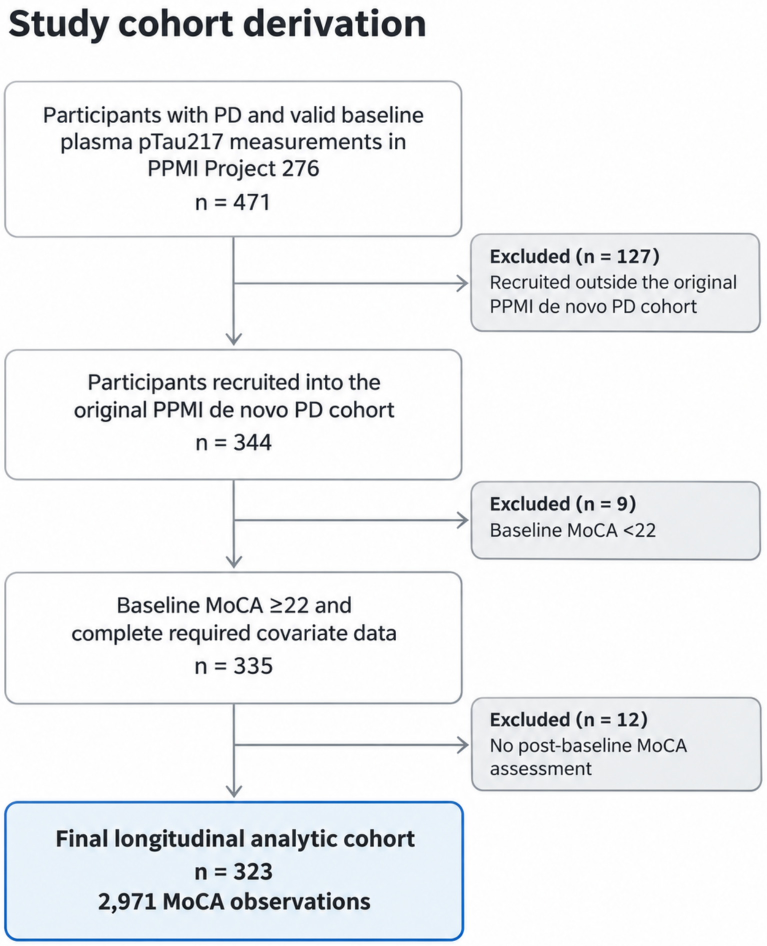



Supplementary Fig. S1 Derivation of the longitudinal analytic cohort. No participants were excluded because of missing required covariate data. MoCA, Montreal Cognitive Assessment; PD, Parkinson’s disease; PPMI, Parkinson’s Precision Medicine Initiative.

**Supplementary Table S1. Primary and sensitivity analyses of the association between baseline plasma pTau217 and longitudinal MoCA change.**

| Analysis | Participants, n | MoCA observations, n | β, points/year per 1-SD higher log10 pTau217 | 95% CI | P value |
| --- | --- | --- | --- | --- | --- |
| Primary model | 323 | 2971 | −0.188 | −0.245 to −0.130 | <0.001 |
| Time interactions included for all baseline covariates | 323 | 2971 | −0.157 | −0.216 to −0.098 | <0.001 |
| Follow-up restricted to the first 5 years | 323 | 1766 | −0.239 | −0.315 to −0.163 | <0.001 |
| Follow-up restricted to the first 10 years | 323 | 2570 | −0.193 | −0.253 to −0.134 | <0.001 |
| Additional adjustment for eGFR | 320 | 2952 | −0.189 | −0.247 to −0.131 | <0.001 |
| Exclusion of participants with an absolute standardized log10-pTau217 value >3 | 320 | 2959 | −0.159 | −0.216 to −0.101 | <0.001 |
| Participants with sporadic PD only | 297 | 2752 | −0.204 | −0.263 to −0.146 | <0.001 |

All models were adjusted for age, sex, education, APOE ε4 carrier status, and disease duration. The eGFR model was additionally adjusted for estimated glomerular filtration rate. The sporadic-PD analysis excluded 26 carriers of PD-associated variants in GBA, LRRK2, or PRKN, including one LRRK2/GBA carrier. CI, confidence interval; eGFR, estimated glomerular filtration rate; MoCA, Montreal Cognitive Assessment; PD, Parkinson’s disease.

**Supplementary Table S2. Associations between baseline plasma pTau217 and longitudinal change in individual cognitive test outcomes.**

| Predominant cognitive construct | Cognitive test | Participants, n | Observations, n | β, SD/year per 1-SD higher log10 pTau217 | 95% CI | Raw P value | $P_{FDR}$ |
| --- | --- | --- | --- | --- | --- | --- | --- |
| Processing speed and attention | SDMT | 323 | 2883 | −0.042 | −0.058 to −0.026 | <0.001 | <0.001 |
| Working memory | LNS | 323 | 2889 | −0.030 | −0.042 to −0.018 | <0.001 | <0.001 |
| Visuospatial function | JLO | 323 | 2870 | −0.028 | −0.042 to −0.014 | <0.001 | <0.001 |
| Semantic fluency | Semantic Fluency Test | 323 | 2890 | −0.026 | −0.041 to −0.012 | <0.001 | <0.001 |
| Verbal learning | HVLT-R Total Recall | 323 | 2891 | −0.019 | −0.033 to −0.006 | 0.004 | 0.007 |
| Delayed verbal memory | HVLT-R Delayed Recall | 323 | 2887 | −0.018 | −0.032 to −0.004 | 0.013 | 0.018 |
| Memory retention | HVLT-R Retention | 323 | 2887 | −0.016 | −0.030 to −0.001 | 0.031 | 0.036 |
| Recognition memory | HVLT-R Recognition Discrimination | 323 | 2883 | −0.006 | −0.020 to 0.007 | 0.376 | 0.376 |

Models were adjusted for age, sex, education, APOE ε4 carrier status, and disease duration. Outcomes were standardized using the baseline mean and SD. Benjamini–Hochberg false-discovery-rate correction was applied across the eight cognitive test outcomes. CI, confidence interval; FDR, false discovery rate; $P_{FDR}$, FDR-adjusted P value; HVLT-R, Hopkins Verbal Learning Test–Revised; JLO, Judgment of Line Orientation; LNS, Letter–Number Sequencing; SDMT, Symbol Digit Modalities Test.

### Supplementary Table S3. Plasma pTau217 concentrations and longitudinal MoCA decline according to baseline CSF-defined amyloid status.

#### Panel A. Baseline plasma pTau217 according to amyloid status

| Group or comparison | Participants, n | Median [IQR], pg/mL | Adjusted geometric-mean ratio | Percentage difference | 95% CI | P value |
| --- | --- | --- | --- | --- | --- | --- |
| Amyloid-negative participants | 188 | 0.144 [0.120–0.177] | — | — | — | — |
| Amyloid-positive participants | 105 | 0.174 [0.135–0.242] | — | — | — | — |
| Adjusted amyloid-positive versus amyloid-negative comparison | 293 | — | 1.251 | 25.1 | 1.142 to 1.371 | <0.001 |

#### Panel B. Longitudinal MoCA models

| Analysis | Participants, n | MoCA observations, n | β, points/year | 95% CI | P value |
| --- | --- | --- | --- | --- | --- |
| Association of pTau217 with MoCA change in amyloid-negative participants | 188 | 1807 | −0.081 | −0.172 to 0.010 | 0.082 |
| Association of pTau217 with MoCA change in amyloid-positive participants | 105 | 902 | −0.273 | −0.359 to −0.186 | <0.001 |
| Time × pTau217 × amyloid-status interaction | 293 | 2709 | −0.192 | −0.318 to −0.066 | 0.003 |
| Time × pTau217 × continuous CSF Aβ42 interaction | 293 | 2709 | 0.128 | 0.063 to 0.193 | <0.001 |
| Association of pTau217 with MoCA change after additional adjustment for amyloid status | 293 | 2709 | −0.183 | −0.246 to −0.119 | <0.001 |

Amyloid positivity was defined as CSF Aβ42 ≤683 pg/mL. The baseline comparison used log10-transformed pTau217 and was adjusted for age, sex, and APOE ε4 carrier status; the geometric-mean ratio compares amyloid-positive with amyloid-negative participants. Effects involving pTau217 are reported per 1-SD higher log10-transformed pTau217; continuous CSF Aβ42 was standardized before analysis. Longitudinal models were adjusted for age, sex, education, APOE ε4 carrier status, and disease duration. CI, confidence interval; CSF, cerebrospinal fluid; IQR, interquartile range; MoCA, Montreal Cognitive Assessment.

### Supplementary Table S4. Associations among baseline plasma pTau217, structural MRI measures, and subsequent MoCA change.

#### Panel A. Cross-sectional MRI associations

| MRI outcome | Participants, n | Standardized β per 1-SD higher log10 pTau217 | 95% CI | P value |
| --- | --- | --- | --- | --- |
| Total hippocampal volume | 278 | −0.221 | −0.348 to −0.093 | <0.001 |
| AD cortical-thickness composite | 278 | −0.045 | −0.173 to 0.083 | 0.485 |

#### Panel B. Longitudinal MRI models

| Model | Marker | Participants, n | MoCA observations, n | β, points/year | 95% CI | P value |
| --- | --- | --- | --- | --- | --- | --- |
| Hippocampal-volume single-marker model | 1-SD lower hippocampal volume | 278 | 2582 | −0.098 | −0.156 to −0.040 | 0.001 |
| pTau217 single-marker model in the MRI subset | pTau217 | 278 | 2582 | −0.181 | −0.243 to −0.120 | <0.001 |
| Combined model | pTau217 | 278 | 2582 | −0.164 | −0.227 to −0.102 | <0.001 |
| Combined model | 1-SD lower hippocampal volume | 278 | 2582 | −0.061 | −0.119 to −0.003 | 0.039 |
| Combined model after exclusion of the MRI outlier | pTau217 | 277 | 2572 | −0.162 | −0.224 to −0.100 | <0.001 |
| Combined model after exclusion of the MRI outlier | 1-SD lower hippocampal volume | 277 | 2572 | −0.052 | −0.112 to 0.008 | 0.091 |
| Cortical-thickness single-marker model | 1-SD lower thickness | 278 | 2582 | −0.029 | −0.088 to 0.029 | 0.324 |
| Cortical-thickness combined model | pTau217 | 278 | 2582 | −0.183 | −0.245 to −0.122 | <0.001 |
| Cortical-thickness combined model | 1-SD lower thickness | 278 | 2582 | −0.017 | −0.073 to 0.039 | 0.548 |

**Panel C. Likelihood-ratio model comparisons**

| Base model | Added marker | LR $\chi^2$ | df | P value |
| --- | --- | --- | --- | --- |
| Clinical + hippocampal volume | pTau217 | 28.057 | 2 | <0.001 |
| Clinical + pTau217 | Hippocampal volume | 12.260 | 2 | 0.002 |

**Panel D. Changes in model-performance indices**

| Base model | Added marker | AIC before | AIC after | ΔAIC | BIC before | BIC after | ΔBIC | Marginal $R^2$ before | Marginal $R^2$ after | $\Delta R^2$ |
| --- | --- | --- | --- | --- | --- | --- | --- | --- | --- | --- |
| Clinical + hippocampal volume | pTau217 | 11237.99 | 11213.93 | −24.06 | 11319.98 | 11307.63 | −12.34 | 0.1000 | 0.1396 | 0.0396 |
| Clinical + pTau217 | Hippocampal volume | 11222.19 | 11213.93 | −8.26 | 11304.18 | 11307.63 | 3.45 | 0.1211 | 0.1396 | 0.0185 |

Cross-sectional hippocampal analyses were adjusted for age, sex, education, APOE ε4 carrier status, disease duration, and estimated total intracranial volume; HC3 robust confidence intervals are reported. Cortical-thickness cross-sectional analyses used the same clinical covariates without intracranial volume. Longitudinal models were adjusted for age, sex, education, APOE ε4 carrier status, and disease duration; hippocampal models were additionally adjusted for estimated total intracranial volume. MRI effects are expressed per 1-SD lower volume or thickness, so negative estimates indicate faster MoCA decline. The outlier sensitivity analysis excluded one participant with an extreme hippocampal-volume value and extreme image-quality metrics. AIC, Akaike information criterion; BIC, Bayesian information criterion; CI, confidence interval; LR, likelihood ratio; MoCA, Montreal Cognitive Assessment; MRI, magnetic resonance imaging.

### Supplementary Table S5. Associations between baseline plasma pTau217 and progression to MoCA-defined cognitive impairment.

#### Panel A. Baseline pTau217 in progressors and non-progressors

| Group or comparison | Participants, n | Median [IQR], pg/mL | Adjusted geometric-mean ratio | Percentage difference | 95% CI | P value |
|---|---|---|---|---|---|---|
| Non-progressors | 281 | 0.147 [0.121–0.184] | — | — | — | — |
| MoCA-defined progressors | 42 | 0.199 [0.140–0.243] | — | — | — | — |
| Adjusted progressor versus non-progressor comparison | 323 | — | 1.310 | 31.0 | 1.148 to 1.495 | <0.001 |

#### Panel B. Cox proportional-hazards models

| Outcome | Participants, n | Events, n | HR per 1-SD higher log10 pTau217 | 95% CI | P value | pTau217 Schoenfeld-test P value | Global Schoenfeld-test P value | C-index |
|---|---|---|---|---|---|---|---|---|
| Progression to MoCA-defined cognitive impairment | 323 | 42 | 2.022 | 1.463 to 2.794 | <0.001 | 0.515 | 0.697 | 0.830 |

#### Panel C. Model-standardized cumulative risks

| Baseline pTau217 level | 5-year cumulative risk, % | 10-year cumulative risk, % |
|---|---|---|
| −1 SD | 3.9 | 6.2 |
| Mean | 7.4 | 11.6 |
| +1 SD | 13.6 | 20.5 |

MoCA-defined cognitive progression was defined as two consecutive available post-baseline MoCA scores ≤21, with event time assigned to the first assessment in the qualifying pair. Cox models were adjusted for age, sex, education, APOE ε4 carrier status, disease duration, and baseline MoCA. Baseline group comparisons used log10-transformed pTau217 and the same covariates. Cumulative risks are marginal standardized predictions that preserve participants’ observed covariates. CI, confidence interval; HR, hazard ratio; IQR, interquartile range; MoCA, Montreal Cognitive Assessment; PH, proportional hazards. The reported C-index represents apparent discrimination in the analysis sample.

**Supplementary Table S6. Longitudinal change in plasma pTau217 overall and according to subsequent MoCA-defined cognitive progression.**

| Analysis or group | Participants, n | pTau217 measurements, n | Log10 slope/year | 95% CI | Annual percentage change | 95% CI | P value |
| --- | --- | --- | --- | --- | --- | --- | --- |
| Overall annual change | 295 | 801 | 0.014 | 0.012 to 0.016 | 3.3 | 2.8 to 3.8 | <0.001 |
| Non-progressors | 256 | 698 | 0.014 | 0.011 to 0.016 | 3.2 | 2.6 to 3.8 | <0.001 |
| MoCA-defined progressors | 39 | 103 | 0.017 | 0.010 to 0.023 | 3.9 | 2.4 to 5.5 | <0.001 |
| Time × progression-status interaction | 295 | 801 | 0.003 | −0.004 to 0.010 | — | — | 0.373 |

Models included random intercepts and random time slopes and were adjusted for age, sex, APOE ε4 carrier status, and disease duration. Annual percentage change was calculated as (10^β−1)×100. Comparisons according to subsequent progression status were descriptive. The interaction is reported on the log10 scale; no annual percentage change is shown because a transformed interaction does not represent a group-specific annual change. CI, confidence interval.
